# Supporting the transfer between long-acting injectable buprenorphine formulations: a population pharmacokinetic simulation study

**DOI:** 10.64898/2026.12.09.26370039

**Authors:** Thi A. Nguyen, Jessica Tait, Rory Marriott, Mubtasim Murshed, Hester Wilson, Bridin Murnion, Carl M. J. Kirkpatrick

## Abstract

**Introduction:** Long-acting injectable buprenorphine (LAIB), Sublocade® will be discontinued in Australia from December 2026. Continued treatment requires transfer to another LAIB, Buvidal®. No studies describe Sublocade to Buvidal or sublingual buprenorphine transfer. Using published population pharmacokinetic models, we assess: PK-informed transfer, Sublocade–Buvidal dose equivalence, upper thresholds, and sublingual-LAIB equivalence.

**Methods:** Two published population pharmacokinetic models for Sublocade® and Buvidal® were recreated. Concentration–time profiles of transfer from Sublocade® to Buvidal® or sublingual buprenorphine were simulated and dosing regimens compared.

**Results:** Sublocade® has a flatter concentration-time profile (peak-to-trough ratio ∼2.1). Buvidal® has greater fluctuation (peak-to-trough ratio ∼4.2–5.9). This leads to an elevated peak buprenorphine concentration if Buvidal 160 mg is given 28 days after the final Sublocade dose, which is avoided by starting at 96 mg, increasing to 128 mg, then 160 mg Buvidal Monthly four weekly. Buprenorphine release from depot Sublocade typically ceases after 4–5 months. Subsequent Buvidal 160 mg produces a peak buprenorphine concentration comparable to Sublocade 300 mg, but only approximately 70% of the average and 45% of the trough concentration, with potential under-dosing. A flatter profile is achieved by shortening the dosing interval (e.g. Buvidal Monthly 128 mg every 2 weeks) rather than larger monthly doses. Sublingual 8/16/24/28 mg/day approximates Buvidal Monthly 64/96/128/160, respectively. Sublingual 16–24 mg/day approximates Sublocade 100 mg. Sublingual dosing of 32 mg/day does not fully attain Sublocade 300 mg exposure.

**Conclusions:** Transfer from Sublocade® to Buvidal® and sublingual is primarily a pharmacokinetic profile-matching problem rather than conventional dose-conversion.

**Key point summary:**

- Transfer from monthly buprenorphine extended-release Sublocade® to Buvidal® requires matching exposure profile, not milligram dose due to different depot release characteristics.
- A single Buvidal Monthly 160 mg injection reproduces the peak of Sublocade® 300 mg but achieves lower average and trough concentrations, risking withdrawal rather than toxicity.
- Shortening the dosing interval (for example, one full injection of the Buvidal Monthly 128 mg formulation every 2 weeks) reproduces the flat Sublocade® profile more comprehensively than giving larger monthly doses based on pharmacokinetic (PK) profile matching.
- 160 mg Buvidal every 3–5 weeks is the highest routine dose; based on PK profiles, a higher or more frequent (off-label) dose could be considered with specialist oversight.
- Matched on average concentration, sublingual buprenorphine 8, 16, 24 and 28 mg daily correspond approximately to Buvidal Monthly 64, 96, 128 and 160 mg respectively. Sublingual buprenorphine 32 mg daily gives lower exposure than Sublocade 300 mg.

## 1 Introduction

Hazardous, harmful or dependent use of opioids affects around 63 million people globally, leading to overdose, injection-related complications, psychosocial harms and opioid dependence [1, 2]. Methadone and buprenorphine are highly effective opioid dependence treatments (ODT) and decrease non-prescribed opioid use, blood-borne virus transmission and overdose fatalities [3, 4]. In 2025, more than 57,000 people in Australia received ODT, with 60% prescribed buprenorphine formulations [5]: sublingual buprenorphine or long-acting injectable buprenorphine (LAIB) (See Table 1 for doses and injection intervals) [6, 7].

**Table 1.** On-label prescribing of buprenorphine products listed on the Australian Register of Therapeutic Goods (ARTG) October 2026.

| **Product** | **Doses available (mg)** | **Dose/Injection interval (days)** |
|---|---|---|
| **Sublingual formulations** |  |  |
| Suboxone | 2, 8 | daily |
| Subutex | 0.4, 2, 8 | daily |
| **LAIB formulations** |  |  |
| Buvidal weekly | 8, 16, 24, 32 | 5-9 |
| Buvidal Monthly | 64, 96, 128, 160 | 21–35 |
| Sublocade | 100, 300 | 28–42 |

In 2025, LAIB accounted for almost 32% of ODT in Australia [5]. LAIB can offer greater flexibility and independence, reducing the need to attend health services for medication administration [8–10]. However, dose may be inadequate and contribute to reduced treatment retention [11, 12].

The Sublocade discontinuation in Australia from 31 December 2026 is a cause for concern for prescribers and patients owing to limited clinical information and protocols to support the transfer from Sublocade [13]. Sublocade and Buvidal are not identical with different absorption kinetics and uncertain dose equivalence [14, 15]. Transition risks over or under-dosing, which may cause sedation or withdrawal symptoms and treatment drop-out respectively. Prescribers need clinical guidance to support patients safely and effectively through transition [16, 17].

Two Australian jurisdictions recently published Sublocade transfer consensus guidance to support clinicians in the absence of published peer-reviewed research [16, 17]. Population pharmacokinetic modelling and simulation offer a practical option [18], where published models, each developed and evaluated on large clinical datasets, can predict concentration–time profiles for transferring between buprenorphine formulations [14, 15]. These predictions can be considered against the predefined exposure thresholds and nominal concentration targets identified to potentially prevent return to substance use and/or inhibition of the mu-opioid receptor [18–21].

We sought to define evidence-based recommendations for PK model-informed:

i. steady-state Sublocade® to Buvidal® transfer
ii. options if evidence of inadequate LAIB dose (over or under exposure)
iii. highest appropriate Buvidal® dose
iv. sublingual and injectable buprenorphine dose equivalence

## 2 Methods

### 2.1 Population pharmacokinetic models

Two published population pharmacokinetic models were used. The Sublocade model (Jones et al. 2021) was developed from 270 participants with opioid dependence and 19,686 buprenorphine concentrations collected over more than a year. These data were well described by a two-compartment disposition with a dual subcutaneous absorption process (a small fast-release fraction and a slow depot) [14]. The Buvidal model (Björnsson et al. 2023) was developed from 252 participants and was best described by a three-compartment disposition with separate absorption sub-models for the sublingual, weekly and monthly formulations [15]. Both published models reported complete parameter sets, allowing independent re-implementation.

### 2.2 Model reproduction and verification

Each model was rebuilt in mrgsolve (R, v4.4.3) [22]. The full between-subject variance–covariance (Ω) matrix was implemented for Sublocade while for Buvidal, only diagonal variances were implemented. Before conducting LAIB transfer simulations, we confirmed the performance of each published model by reproducing the steady-state exposure estimates and concentration-time profiles reported in the original publication. Models were considered suitable for analysis only when the reproduced results matched the published findings within 15% of the reference profiles [23, 24].

### 2.3 Simulations

Two complementary simulations were undertaken. Firstly, deterministic simulations were utilized to predict the profile of a single typical patient (all random effects set to zero, reference covariates) to allow direct comparison against Australian Therapeutic Goods Administration (TGA) approved doses in terms of population average peak (C_max_), average (C_avg_, the area under the concentration–time curve divided by the dosing interval) and trough (C_min_) concentrations [6, 7]. Secondly, Monte-Carlo simulations generated virtual populations (n=1500 patients per scenario) to provide individual patient parameters to create concentration-time profiles. Population median with a 90% prediction interval (5^th^–95^th^ percentiles) was then calculated for the 1500 virtual patients. All covariates were fixed at their reference values, ensuring that observed differences were attributable solely to between-subject pharmacokinetic variability and formulation kinetics.

Transfer from Sublocade to Buvidal was simulated by superposition, in which the plasma concentration–time profiles of residual Sublocade and incoming Buvidal were simulated separately and summed. This approach was considered appropriate because both formulations contain the same active molecule, buprenorphine displays linear pharmacokinetics across the relevant exposure range, and the models estimated similar clearance values (∼52 L/h).

### 2.4 Exposure metrics and comparisons

For each regimen at steady state, we extracted the C_max_, C_avg_, and C_min_. The peak-to-trough ratio (flatness) was calculated to quantify concentration–time profile fluctuation arising from the distinct depot release kinetics of Sublocade and Buvidal. As buprenorphine clearance is constant and linear across approved dosage ranges, C_avg_ is driven by total drug amount administered over a time period (e.g. 300mg per 28 days for Sublocade 300), whereas C_max_ and C_min_ are set by the dosing interval (a shorter interval gives a flatter profile) and the release characteristics of the depot i.e. formulation dependent. For comparison metrics, two regimens were judged equivalent when their C_avg_ matched; C_max_, C_min_ and flatness were then compared. For the upper-threshold analysis, the maximum approved dose (Buvidal® Monthly 160 mg) was simulated across the virtual population to define the expected upper limit of C_max_. Higher-dose regimens were summarised by the proportion of patients with predicted C_max_ exceeding the 95^th^ percentile C_max_ observed with Buvidal® Monthly 160 mg. Concentrations were expressed in ng/mL (equivalent to µg/L). Pharmacodynamic thresholds of 1 ng/mL (for withdrawal suppression; ∼50% μ-opioid receptor occupancy) and 2–3 ng/mL (for blockade; ∼70% occupancy) were overlaid as fixed reference lines and were not themselves modelled [19–21]. The extent to which concentrations exceeded these specified threshold(s) were also quantified.

### 2.5 Software, ethics and use of AI

All modelling and simulation used R with mrgsolve [22]. The study used published model parameters and simulated (virtual) patients. As no individual patient data were accessed, ethical approval was not required. Enterprise artificial-intelligence tools (Gemini) were used to assist with code drafting, figure preparation and language editing; all methods, results and interpretations were defined, checked and verified by the authors, who take full responsibility for the content.

## 3 Results

### 3.1 Model verification and the exposure gap

Both models reproduce their published steady-state exposures closely (deviation for C_max_, C_avg_ and C_min_ within rounding of the reported values and matching the published variability, Supplementary Materials). The two buprenorphine formulations differ markedly in concentration-time profile (Table 2). Sublocade 300 mg has a notably flat profile (peak:trough ratio ∼1.8; C_max_ ∼9.9, C_avg_ 6.6, C_min_ 5.4 ng/mL), whereas Buvidal Monthly’s profile is more fluctuated (peak:trough ratio ∼4.5). Buvidal monthly 160 mg while reproducing the Sublocade 300 mg C_max_, produces only ∼70% of the C_avg_ and ∼45% of the C_min_.

**Table 2.**
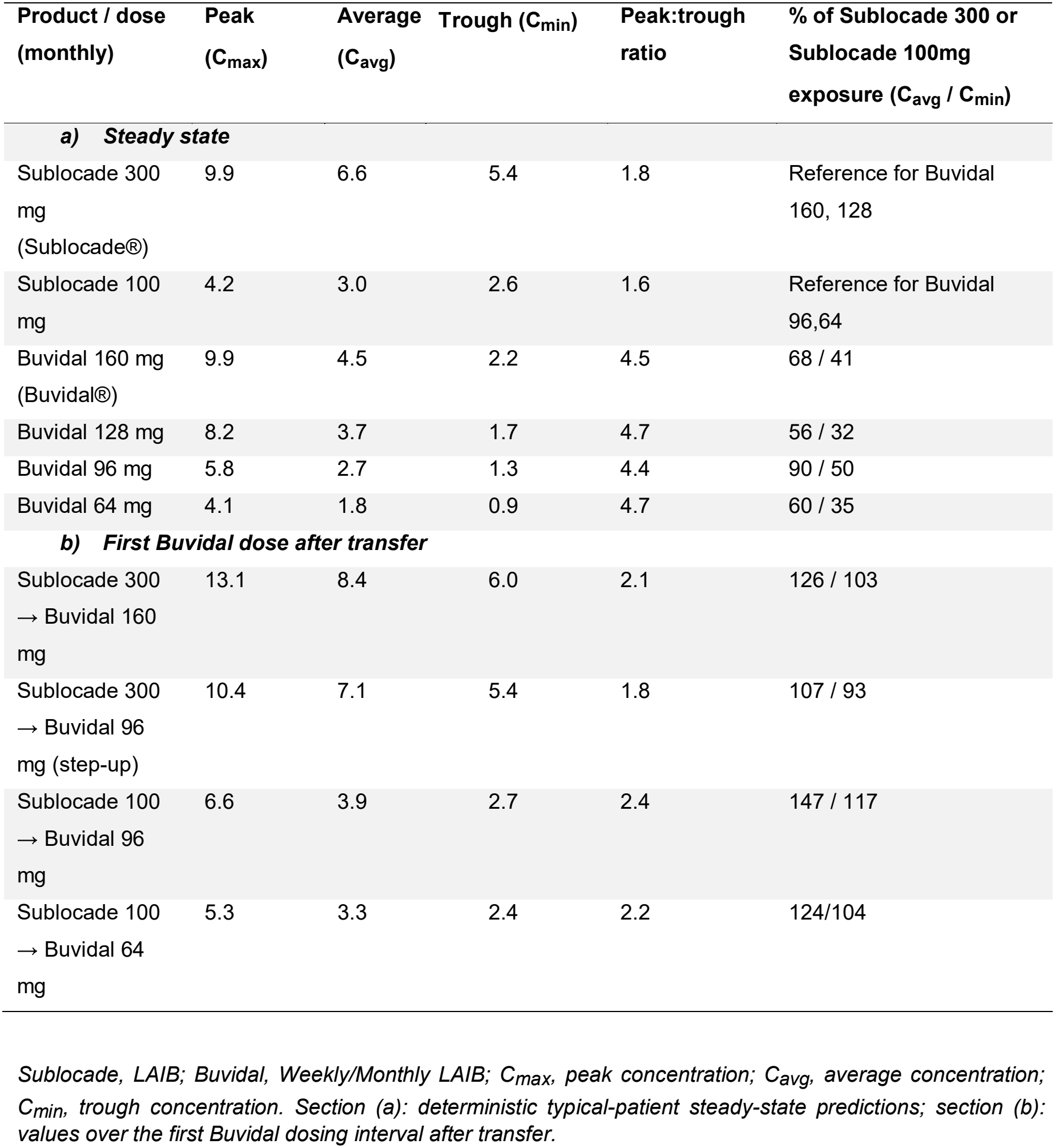
Deterministic buprenorphine exposures for Sublocade and Buvidal LAIB monthly formulations at steady state (a) and for the first Buvidal dose after transfer (b). Concentrations in ng/mL (= µg/L).

### 3.2 Objective 1 — PK model-informed transfer from steady-state Sublocade to Buvidal

The transfer from steady-state Sublocade to steady-state Buvidal is presented in Figure 1. Commencing Buvidal on day 28 post last Sublocade dose raises the combined buprenorphine C_max_ concentration above the prior Sublocade steady-state C_max_ by ∼35% (Sublocade 300 → Buvidal 160 mg) and ∼70–77% (Sublocade 100 → Buvidal 96 mg) for the first 2-3 Buvidal doses. As Sublocade depletes over 4–5 months in the median patient (Figure 1), transitioning to monthly Buvidal 160 mg maintains a comparable median C_max_ (∼102% of the Sublocade 300 mg reference) but results in lower C_avg_ (∼75%) and C_min_ (∼46%). Consequently, total trough concentrations in the lowest 5^th^ percentile of patients, those with the fastest Sublocade washout and lowest Buvidal exposure, approach the 2–3 ng/mL blockade band by around 3 months after transfer. Transferring Sublocade® 100 mg to Buvidal® Monthly 96 mg matches C_avg_ (∼97%) but again results in lower C_min_ (∼59%), particularly towards the end of the dosing interval (Figure 1b).

**Figure 1.**
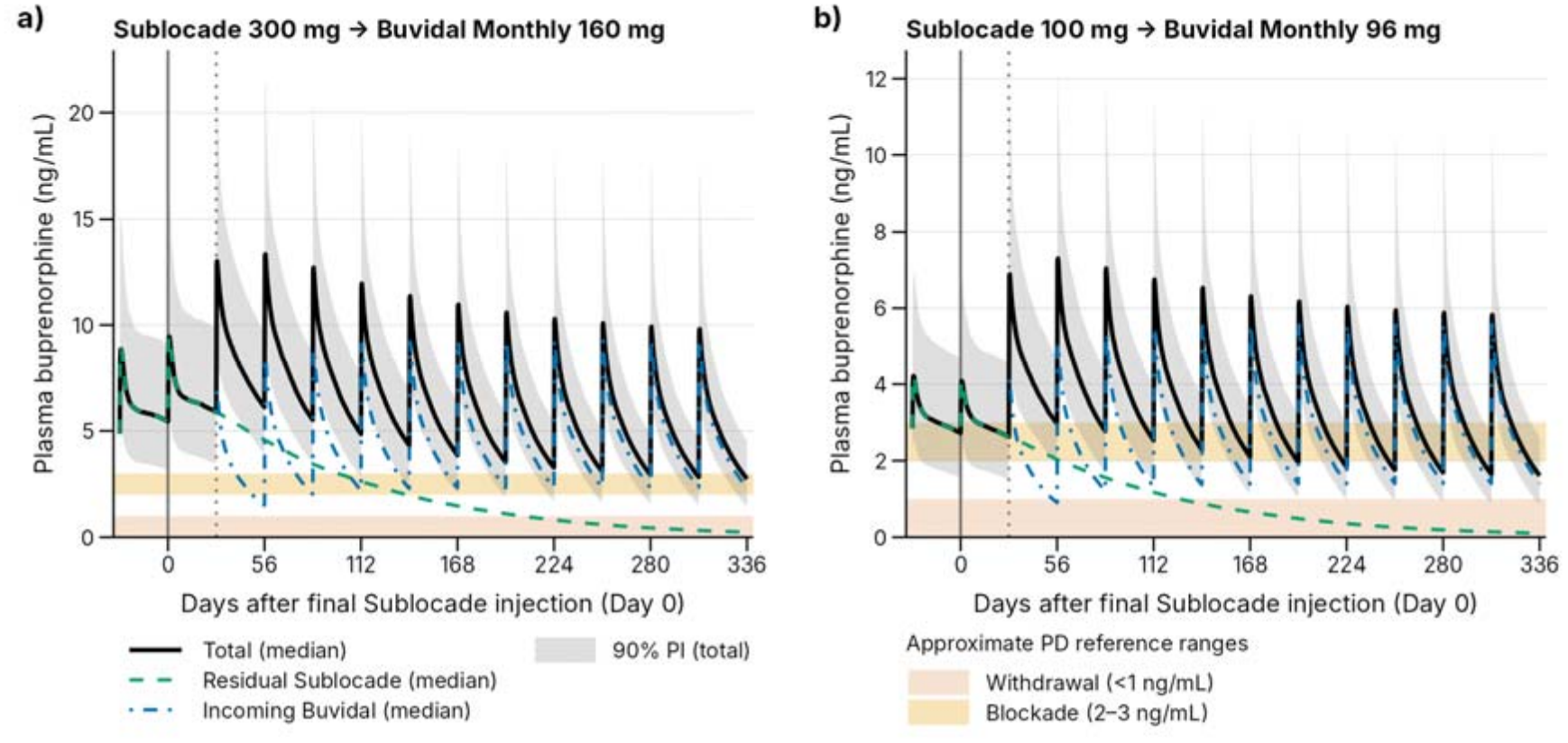
Monte Carlo simulated transfer from steady-state Sublocade to Buvidal Monthly (population median with 90% prediction interval). a) Sublocade 300 mg to Buvidal Monthly 160 mg; b) Sublocade 100 mg to Buvidal Monthly 96 mg. The black line is total plasma buprenorphine; dashed orange line is the residual Sublocade and dashed blue line is incoming Buvidal; the orange band marks the blockade range (2–3 ng/mL) and the red band the withdrawal threshold (<1 ng/mL). Day 0 (grey vertical solid line) is the final Sublocade injection and vertical dotted line is the first Buvidal injection.

### 3.3 Objective 2 — Optimising dose to maintain steady-state C_avg_ and high dose off-label regimens

Residual Sublocade® exposure maintains C_avg_ concentrations during the first months after transfer (Figure 1). However, once residual Sublocade® exposure has declined and Buvidal® reaches steady state, currently recommended dosing regimens result in substantially lower C_min_. Because average exposure is primarily driven by dose and the interval between injections, under-exposed patients may require higher doses or shorter dosing intervals. Across the simulated dose and interval combinations (Figure 2, Table 3), repeated Buvidal 160mg three-weekly gives a C_min_ of 3.7 ng/mL (Figure 2), 31% below the 5.4 ng/mL seen with Sublocade 300mg monthly (Table 2). Sublocade 300 mg is best matched by Buvidal Monthly 128 mg given two-weekly (C_max_ 112%, C_avg_ 111%, C_min_ 96% of the Sublocade reference; peak:trough ratio 2.0). This provides an exposure profile more closely aligned than any Buvidal Monthly injection given every 3-5 weeks (Figure 2, Table 3).

**Figure 2.**
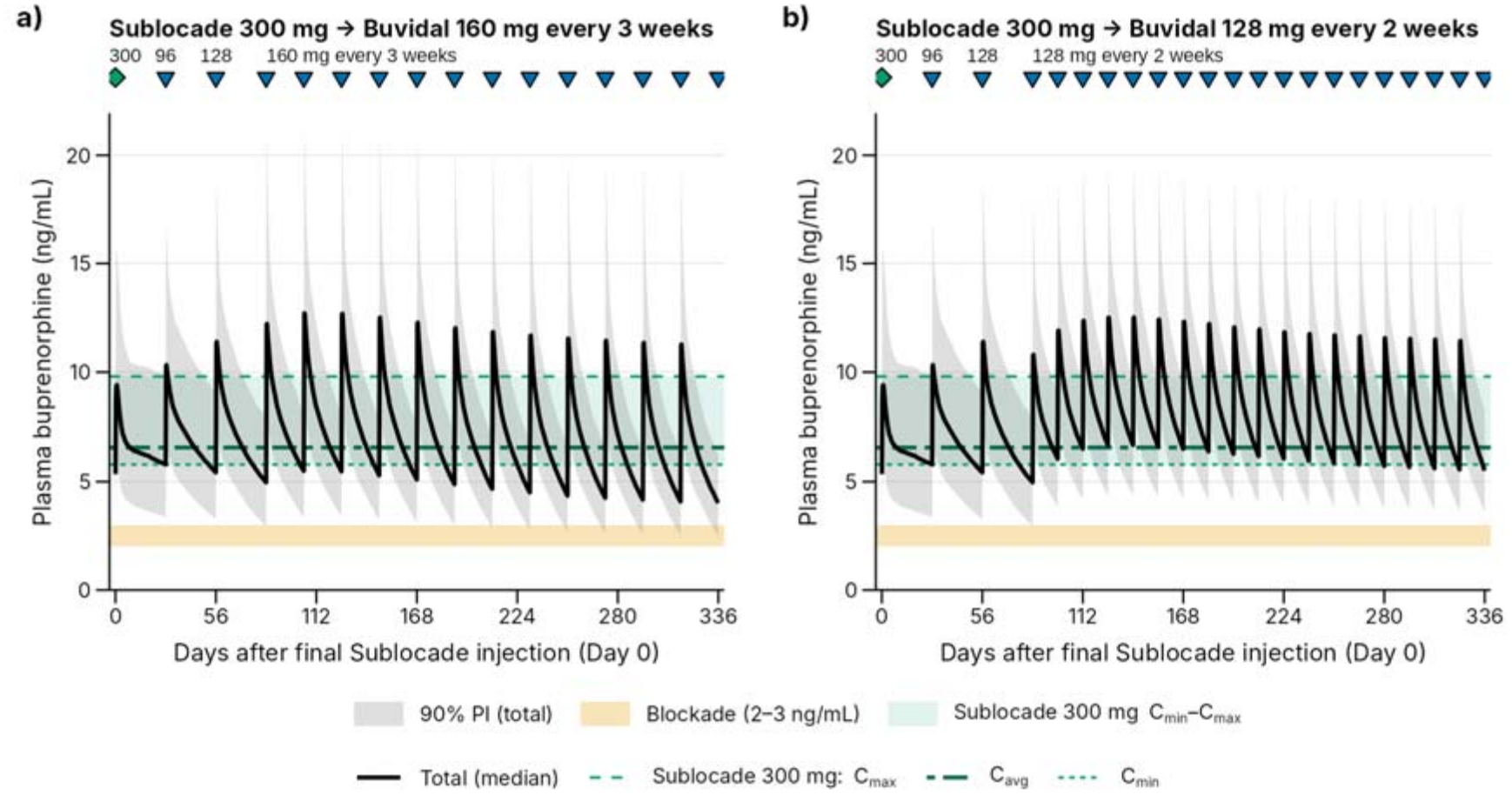
Steady-state profiles for Buvidal regimens intended to reproduce Sublocade 300 mg exposure (population median with 90% prediction interval). a) Sublocade 300 mg to Buvidal Monthly 160 mg every 3 weeks; b) Sublocade 300 mg to Buvidal Monthly 128 mg every 2 weeks. The black line is total plasma buprenorphine; the orange band marks the blockade range (2–3 ng/mL) and the green band is the Sublocade equivalent exposure with dashed green lines being C_max_, C_avg_ and C_min_. Day 0 is the final Sublocade injection.

**Table 3.**
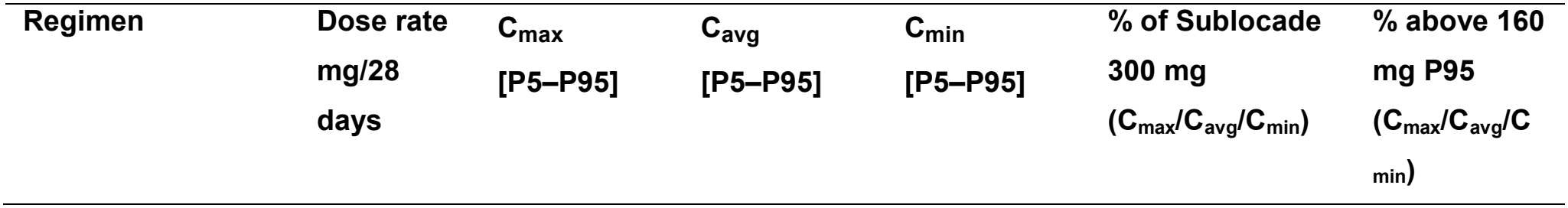
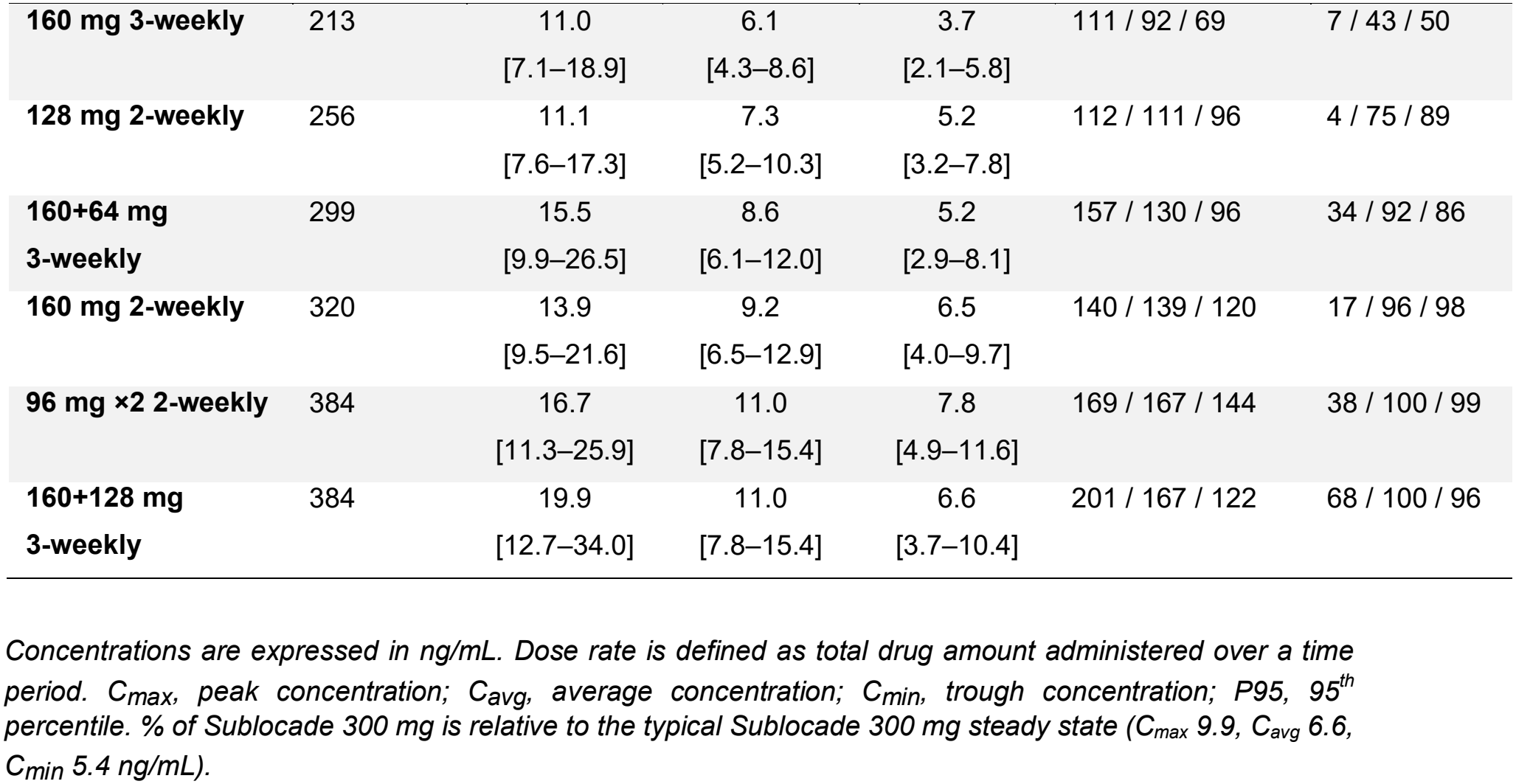
Simulated high dose off-label Buvidal regimens: steady-state exposure (population median [5^th^–95^th^ percentile]), median exposure relative to Sublocade 300 mg, and the proportion of the virtual population exceeding the 95^th^ percentile exposure of the maximum approved dose (160 mg monthly). Reference 95^th^ percentiles: C_max_ 17.3, C_avg_ 6.4, C_min_ 3.7 ng/mL.

### 3.4 Objective 3 — An upper threshold (C_max_) for continuing Buvidal

Using Buvidal Monthly 160 mg as the comparator, we evaluate dosing regimens using altered dose and dose interval. These regimens are expressed as the proportion of patients whose exposure exceeds the reference 95^th^ percentiles produced by Buvidal 160 mg (C_max_ 17.3, C_avg_ 6.4, C_min_ 3.7 ng/mL; Table 3). More frequent dosing regimens raise C_avg_ and C_min_ while keeping C_max_ within the simulated reference range. For example, 128 mg two-weekly places ∼75% of patients above the reference C_avg_ yet only ∼4% above the reference C_max_. In contrast, larger doses, e.g. 160 + 128 mg, three-weekly, result in most patients achieving higher concentrations across all metrics (68%, 100% and 96% above on C_max_, C_avg_ and C_min_ respectively - Table 3).

### 3.5 Objective 4 — Sublingual-to-injectable dose equivalence

Using C_avg_ as the basis for comparison, sublingual and injectable doses are approximately equivalent only at lower buprenorphine concentrations (Figures 3–5). Sublingual bioavailability is low and dose-dependent (∼14–21%), with a higher C_max_ but a low C_avg_ and C_min_ in contrast to the flatter subcutaneous formulations. Approximate C_avg_-matched dose correspondences are summarized in Table 4, with Figures 4 and 5 also detailing the corresponding C_max_ and C_min_ comparisons. Sublingual 32 mg/day does not achieve the Sublocade 300 mg C_avg_. A dose of 44 mg/day sublingual buprenorphine is required to match the C_avg_ from a 300mg Sublocade dose (off-label in Australia) [6].

**Figure 3.**
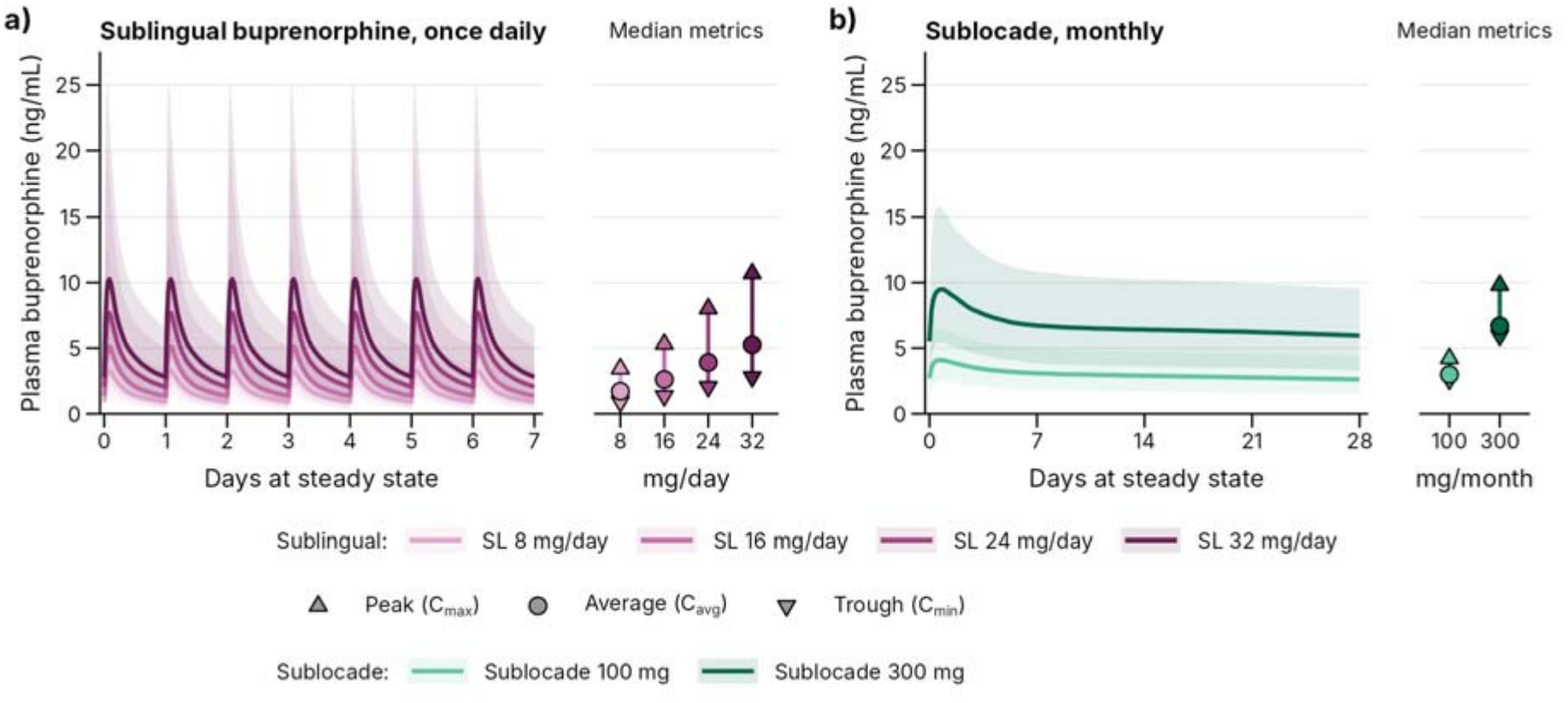
Sublingual-to-injectable dose correspondence anchored on steady-state average exposure (C_avg_). a) Sublingual dosing is peaky with a low trough; b) the injectable depots are flat and sustained. The maximum sublingual dose (32 mg/day) does not reach the Sublocade 300 mg C_avg_. Bars/ranges show the trough (C_min_), C_avg_ and peak (C_max_) at steady state for matched sublingual and injectable doses.

**Figure 4.**
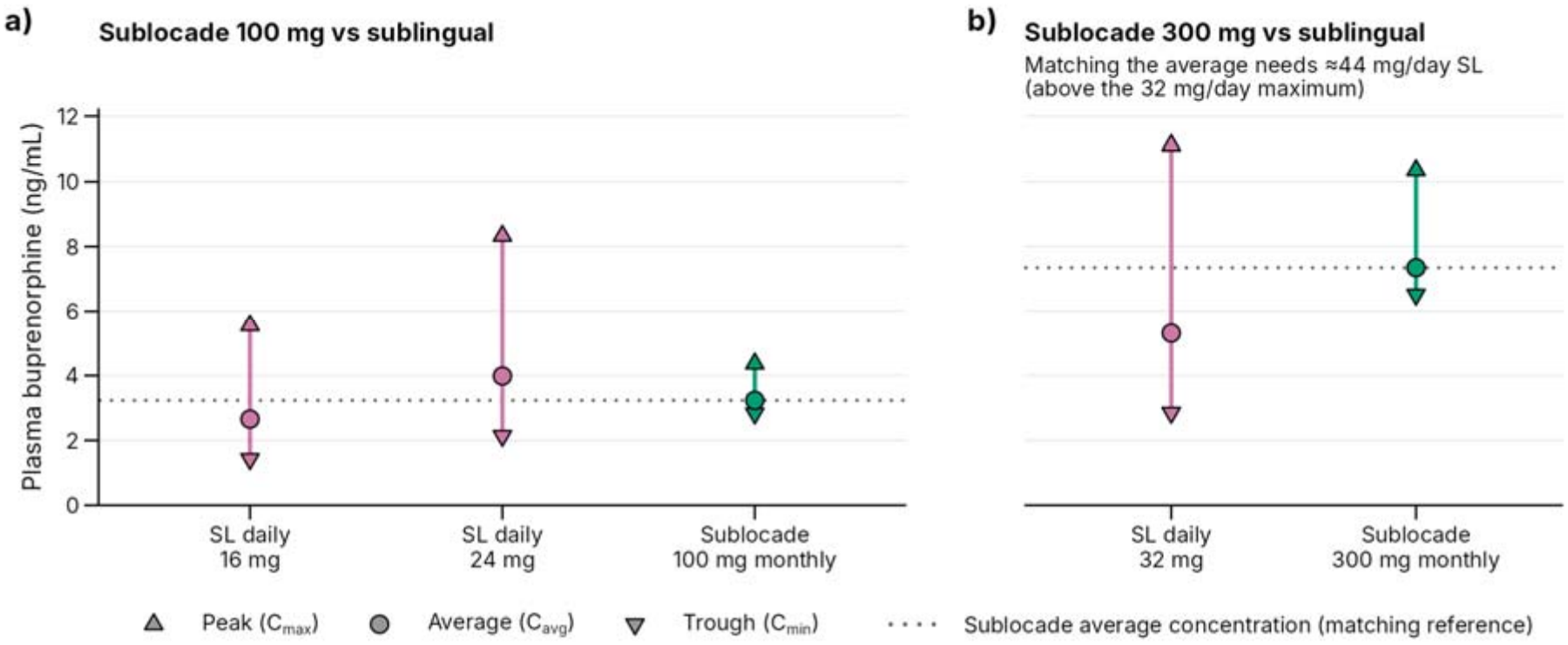
Sublingual-to-Sublocade dose equivalence.

**Figure 5.**
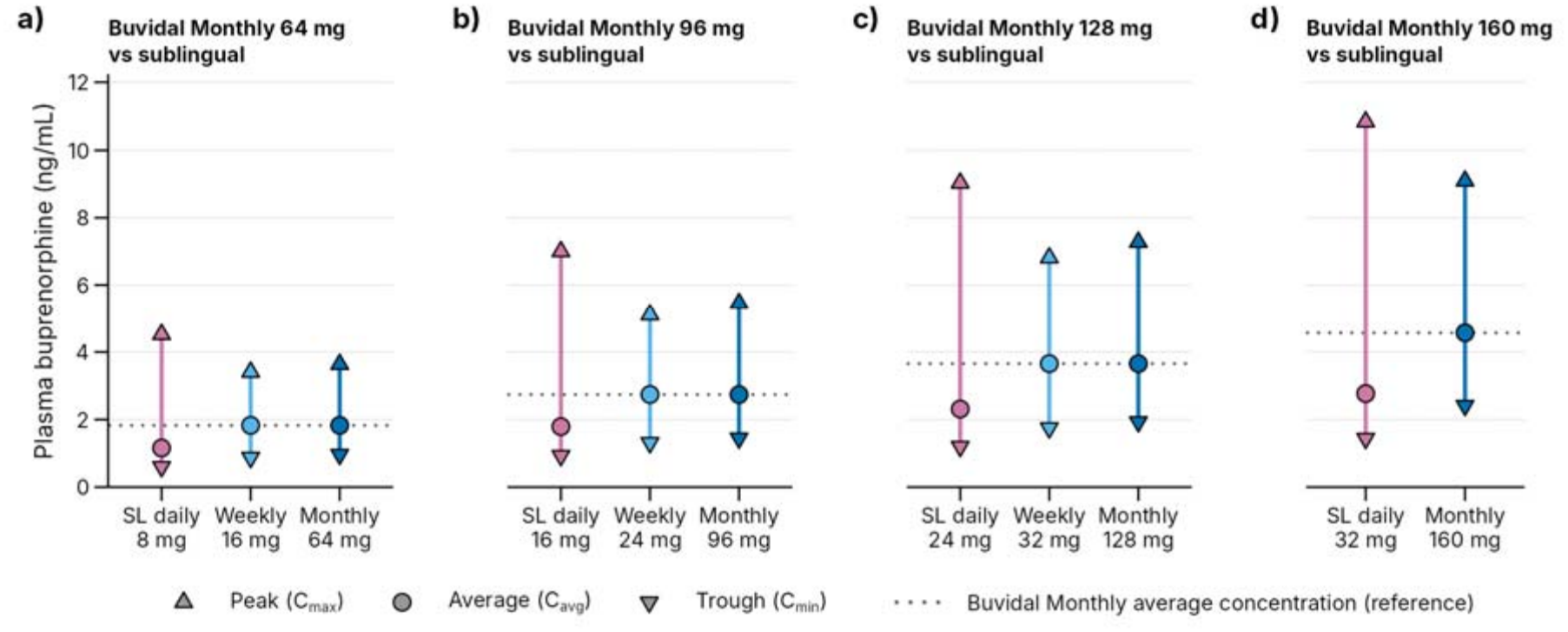
Sublingual-to-Buvidal dose equivalence.

**Table 4.**
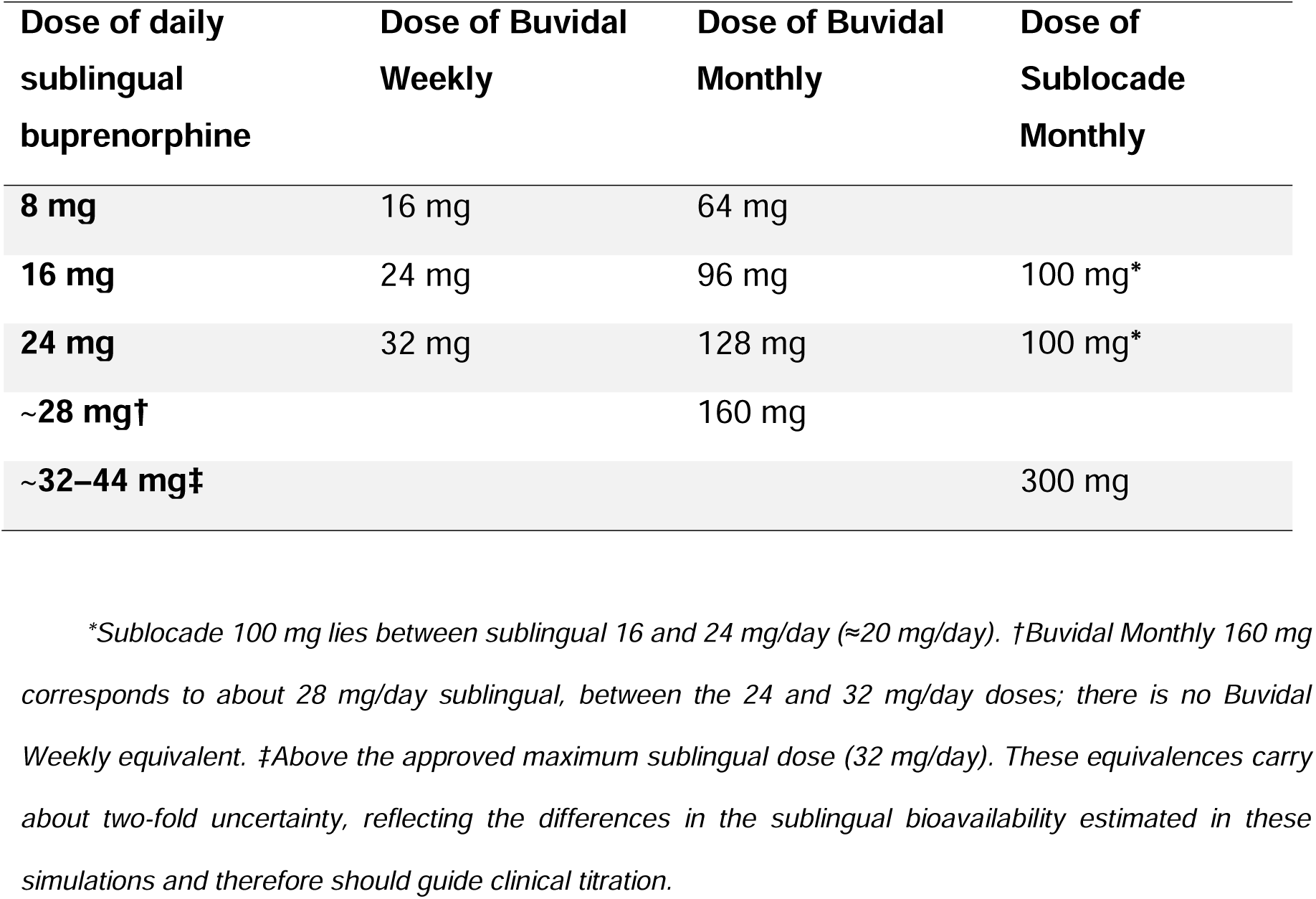
Approximate dose correspondence by average concentration (C_avg_) between daily sublingual buprenorphine, Buvidal and Sublocade (typical patient simulations at steady state)

## 4 Discussion

This paper uses population pharmacokinetic modelling and simulation i.e. quantitative clinical pharmacology, to describe and evaluate the pharmacokinetic profile of buprenorphine in different scenarios to assist with informing clinical decision-making for LAIB products.

While the products share the same active pharmaceutical ingredient, buprenorphine, they differ substantially in their concentration–time profiles due to formulation release characteristics. Buvidal and Sublocade concentration–time profile comparison demonstrates that C_max_, C_min_, peak:trough ratio and C_avg_ do not align. Therefore, when choosing which Buvidal dose is “equivalent” to Sublocade dose depends entirely on which exposure metric is chosen as the reference e.g. C_max_ *vs*. C_min_ *vs*. C_avg_. Transfer from Sublocade to Buvidal is therefore best understood as a challenge of matching two distinct plasma concentration–time profiles due to formulation release characteristics rather than of equivalent milligrams. Most importantly, at the two clinically decisive points: C_max_ where the Buvidal formulation produces a higher C_max_, and lower C_min_ compared to Sublocade. Using a single concentration-time metric, such as C_max_, to define dose equivalence (e.g. Sublocade® 300 mg ≈ Buvidal® 96 mg) fails to account for the greater peak-to-trough fluctuation with Buvidal®, which results in lower concentrations between doses and may therefore require higher doses to achieve comparable sustained buprenorphine exposure and clinical effect.

Although buprenorphine has a lower propensity to cause opioid-induced ventilatory impairment than full opioid agonists, elevated Buvidal® C_max_ immediately after transfer, due to additive exposure from residual Sublocade® and newly administered Buvidal®, may increase this risk, particularly in patients with concurrent sedative use, obesity or cardiovascular disease [25]. Higher C_max_, such as those seen on immediate transfer with a single dose of Buvidal Monthly 160mg given 28 days after Sublocade administration, may exacerbate this risk. An elevated C_max_ may cause sedation that impacts day-to-day function [25–27]. Our simulations suggest that transfer to attenuate high C_max_ is achieved by stepping the Buvidal dose up over the first few months (reducing potential toxicity risk from residual Sublocade); for example Buvidal Monthly 96 → 128 → 160 mg given every 3-5 weeks, which limits the predicted rise in combined C_max_ to 6–27%, compared with 32–38% when starting at 160 mg. However, in lower-risk situations where the impact of a higher C_max_ may be less, a higher transfer Buvidal dose could be considered. This decision should be informed by patient’s co-ingestants and comorbidities.

Once buprenorphine release from the Sublocade® depot has ceased, low C_min_ at Buvidal® steady state becomes the greater concern. Inadequate C_min_ can allow breakthrough withdrawal and craving, driving return to non-prescribed opioid use and treatment disengagement with poorer outcomes [28]. Therefore, under-dosing, rather than toxicity, is the more likely consequence of a conventional milligram-to-milligram dose conversion. The usual strategies for addressing low trough concentrations, namely increasing the dose or shortening the dosing interval, will also increase C_avg_ because more drug is administered over time. C_min_, however, depends on how this dose is divided over time. For the same total dose per 28 days, a shorter interval gives a flatter profile, with a lower C_max_ and a higher C_min_ (Table 3). Shortening the interval therefore more closely replicates the flat Sublocade release profile than giving a larger injection. For patients who need more than 160 mg every 3 weeks, shortening the dose interval is preferable to a larger single large injection, although intervals shorter than 3 weeks are off-label [6].

Although Buvidal concentrations fluctuate more than Sublocade, its terminal half-life is approximately 19–25 days and wash-out occurs over weeks, giving clinicians time to review patients and adjust treatment. Because steady state is reached only after approximately 8–12 weeks, the effect of a change in dose or dosing interval should be assessed at the end of the dosing interval after at least four monthly injections at the new regimen.

For objective 3, the proposed upper threshold is a governance boundary, not a safety limit. No plasma concentration reliably predicts buprenorphine toxicity: Buvidal regulatory evaluation found no concentration-related safety signal, and forensic studies of buprenorphine-related deaths in Sweden and Australia implicated sedative co-ingestants [26, 28, 29]. The typical C_max_ observed with Buvidal 160 mg Monthly therefore marks the upper limit of typical exposure, not a toxic threshold, and the highest registered Buvidal regimen is used as a pragmatic benchmark for routine care. Higher Buvidal doses remain clinically justifiable, e.g. for high tolerance, or for persistent withdrawal, but need greater caution with limited respiratory reserve or co-use of sedatives. When higher exposure is needed to manage withdrawals, the same principle applies: shortening the interval keep C_max_ within the typical concentrations seen with the approved dose range, whereas combining larger injections does not (Table 3).

Therefore, we concur with current TGA approval on highest usual dose: Buvidal Monthly 160 mg every 21–35 days, or Buvidal Weekly 32 mg every 5–9 days. However, patients who still have withdrawal at the end of the interval on Buvidal Monthly 160 mg every 3 weeks, switching to Buvidal Monthly 128 mg every 2 weeks will raise the C_min_ (median 5.2 vs 3.7 ng/mL) without raising C_max_ (11.1 vs 11.0 ng/mL). Simulations support that this regimen most closely reproduces the Sublocade 300 mg exposure and leads to only about 4% of patients with a C_max_ above the typical range for Buvidal 160 mg monthly (Table 3). We note that prescribing and administering Buvidal Monthly at a shorter interval than 21 days (Table 1) would be considered off-label prescribing. Off-label prescribing is common in Australia and can be an appropriate response to complex disease that does not respond to routine treatment [30]. Guiding principles to support decision-making and governance are well established and were recently updated [31]. Off-label prescribing of Buvidal could therefore be considered in a specialist setting within the CATAG framework, with shared decision-making and informed consent. Clinical need should be reviewed critically at the end of dose interval once the new regimen approaches steady state.

Our sublingual comparison also has practical implications (Table 4). Because sublingual bioavailability varies widely between individuals; dose equivalences between sublingual and subcutaneous buprenorphine reflect averages across a typical patient population and therefore should guide rather than replace clinical titration.

This study has several limitations. Predictions, achieved via industry-standard pharmacometrics simulation approaches, rest on published models and cannot substitute for clinical data on optimal approaches to transfer between these two buprenorphine formulations. They may inform, not replace, clinical judgement. Second, the two models come from different populations and estimate sublingual bioavailability differently, giving roughly two-fold uncertainty in sublingual-to-injectable equivalence. Third, we modelled the parent drug only; norbuprenorphine, which contributes to respiratory depression and is produced in lower amounts by LAIB than sublingual dosing, is not captured [32]. Finally, pharmacodynamic thresholds were applied as fixed reference values drawn from receptor-occupancy studies rather than estimated pharmacokinetic/pharmacodynamic values, so they are indicative rather than validated therapeutic targets. These reference values may not be adequate to prevent relapse for patients with high opioid tolerance [19, 21], who may have been treated with high-dose Sublocade. These gaps should be acknowledged explicitly in any dosing guidance.

Given that buprenorphine concentrations are not routinely measured in clinical practice, our predictions are best tested through prospective clinical evaluation. Patients transferring from Sublocade to Buvidal and the off-label interval-shortened regimens need outcomes such as withdrawal symptoms, craving, non-prescribed opioid use, adverse effects and treatment retention measured. Future studies should examine how buprenorphine exposure relates to clinical response, particularly in groups under-represented in the original model datasets, i.e. patients needing high doses, obesity, pregnancy or taking other sedating drugs.

## 5 Conclusions

Sublocade’s withdrawal from Australia makes evidence-based transfer to Buvidal a priority. Starting Buvidal Monthly 160 mg 28 days after the last Sublocade dose produces a first-dose C_max_ above the Sublocade C_max_, although the clinical significance of this is unclear. A stepped transfer (Buvidal Monthly 96 mg, then 128 mg, then 160 mg) attenuates the C_max_ while Sublocade washes out. At steady state, Buvidal 160 mg monthly gives a lower C_avg_ and C_min_ than Sublocade 300 mg, so under-dosing is more risk than toxicity. For patients who remain symptomatic at the end of the dosing interval, shortening the interval reproduces the Sublocade profile better than larger doses, but is off-label and may require specialist review. LAIB’s slow wash-out creates time for patient review before every injection and tailored care during restabilisation.

## Data Availability

All data produced in the present study are available upon reasonable request to the authors

## Acknowledgements

None to declare.

## Data availability statement

The model code and simulation scripts supporting this study can be available from the corresponding author. All underlying model parameters are available in the cited source publications.

## Notes

**Conflicts of interest:** HW has received funding for untied educational presentations and expert advisory panels with Indivior and Camurus. The other authors have no interests to declare. No funding was received to perform this study. Constraints on publishing: none.

### Competing Interest Statement

HW has received funding for untied educational presentations and expert advisory panels with Indivior and Camurus. The other authors have no interests to declare. No funding was received to perform this study.

### Author Declarations

(1) Jones AK, Ngaimisi E, Gopalakrishnan M, Young MA, Laffont CM. Population Pharmacokinetics of a Monthly Buprenorphine Depot Injection for the Treatment of Opioid Use Disorder: A Combined Analysis of Phase II and Phase III Trials. Clin Pharmacokinet. 2021;60(4):527-40. (2) Bjornsson M, Acharya C, Strandgarden K, Tiberg F. Population Pharmacokinetic Analysis Supports Initiation Treatment and Bridging from Sublingual Buprenorphine to Subcutaneous Administration of a Buprenorphine Depot (CAM2038) in the Treatment of Opioid Use Disorder. Clin Pharmacokinet. 2023;62(10):1427-43.

## References

1. UNODC. World Drug Report 2026. 2026.

2. Haber PS, Demirkol A, Lange K, Murnion B. Management of injecting drug users admitted to hospital. Lancet. 2009;374(9697):1284–93.

3. Organisation WH. WHO Model List of Essential Medicines - 23rd list. 2023 26/07/2023.

4. Degenhardt L, Grebely J, Stone J, Hickman M, Vickerman P, Marshall BDL, et al. Global patterns of opioid use and dependence: harms to populations, interventions, and future action. Lancet. 2019;394(10208):1560–79.

5. AIHW. National Opioid Pharmacotherapy Statistics Annual Data Collection. 2025 27/03/2026.

6. TGA. BUVIDAL MONTHLY buprenorphine 160 mg/0.45 mL modified release solution for injection (341073) 2018 [Available from: https://www.tga.gov.au/resources/artg/341073.

7. TGA. SUBLOCADE buprenorphine 300 mg/1.5 mL modified release solution for injection pre-filled syringe (with needle) (303753) 2019 [Available from: https://www.tga.gov.au/resources/artg/303753.

8. Henderson C, Walker S, Lloyd Z, Gibbs D, Romero L, Stoove M. Qualitative evidence of service user experiences and perspectives on long-acting injectable buprenorphine for opioid treatment - a scoping review. Int J Drug Policy. 2026;157(Pt A):105468.

9. Fish R, Mateus C, Maiden H, Lawson E, Limmer M. Long acting injectable buprenorphine: Perspectives from service-users, staff and stakeholders. Drug Alcohol Depend Rep. 2025;15:100328.

10. White B, Little S, Haber PS, Roberts J, Nolan E, Lintzeris N, et al. Treatment satisfaction and patient reported outcomes among people with opioid use disorder participating in an open-label, non-randomised trial of long-acting injectable buprenorphine treatment in Australian custodial settings. Drug Alcohol Rev. 2025;44(2):640–8.

11. Chidwick K BC, Gisev N, Farrell M, Degenhardt L. NDARC Technical Report: Real-world dosing intervals of long-acting buprenorphine for opioid agonist treatment. Sydney: UNSW; 2023.

12. Johnson B, Flensburg OL, Capusan AJ. Patient perspectives on depot buprenorphine treatment for opioid addiction - a qualitative interview study. Subst Abuse Treat Prev Policy. 2022;17(1):40.

13. AIVL. Sublocade Will No Longer Be Available in Australia After December 2026 2026 [updated 02/07/2026. Available from: https://aivl.org.au/sublocade-australia-discontinued/.

14. Jones AK, Ngaimisi E, Gopalakrishnan M, Young MA, Laffont CM. Population Pharmacokinetics of a Monthly Buprenorphine Depot Injection for the Treatment of Opioid Use Disorder: A Combined Analysis of Phase II and Phase III Trials. Clin Pharmacokinet. 2021;60(4):527–40.

15. Bjornsson M, Acharya C, Strandgarden K, Tiberg F. Population Pharmacokinetic Analysis Supports Initiation Treatment and Bridging from Sublingual Buprenorphine to Subcutaneous Administration of a Buprenorphine Depot (CAM2038) in the Treatment of Opioid Use Disorder. Clin Pharmacokinet. 2023;62(10):1427–43.

16. NSW Health. Discontinuation of Sublocade from the NSW Opioid Treatment Program NSW2026 [updated 21/08/2026. Available from: https://www.health.nsw.gov.au/aod/professionals/Pages/sublocade-discontinuation.aspx.

17. EMPHN. Sublocade® discontinuation: what healthcare providers need to know Victoria2026 [updated 21/09/2026. Available from: https://emphn.org.au/news/sublocade-discontinuation-what-healthcare-providers-need-to-know/.

18. Nguyen TA, Kirubakaran R, Schultz HB, Wong S, Reuter SE, McMullan B, et al. Analytical and Non-Analytical Variation May Lead to Inappropriate Antimicrobial Dosing in Neonates: An In Silico Study. Clin Chem. 2023;69(6):637–48.

19. Greenwald M, Johanson CE, Bueller J, Chang Y, Moody DE, Kilbourn M, et al. Buprenorphine duration of action: mu-opioid receptor availability and pharmacokinetic and behavioral indices. Biol Psychiatry. 2007;61(1):101–10.

20. Greenwald MK, Johanson CE, Moody DE, Woods JH, Kilbourn MR, Koeppe RA, et al. Effects of buprenorphine maintenance dose on mu-opioid receptor availability, plasma concentrations, and antagonist blockade in heroin-dependent volunteers. Neuropsychopharmacology. 2003;28(11):2000–9.

21. Laffont CM, Ngaimisi E, Gopalakrishnan M, Ivaturi V, Young M, Greenwald MK, et al. Buprenorphine exposure levels to optimize treatment outcomes in opioid use disorder. Front Pharmacol. 2022;13:1052113.

22. Baron KT. mrgsolve: Simulate from ODE-Based Models 2026 [updated 21/03/2026. Available from: https://mrgsolve.org/vignette/.

23. EMA. ICH M10 on bioanalytical method validation - Scientific guideline 2023 [Available from: https://www.ema.europa.eu/en/scientific-guidelines/ich-m10-bioanalytical-method-validation.

24. EMA. Guideline on the pharmacokinetic and clinical evaluation of modified release dosage forms 2014 [Available from: https://www.ema.europa.eu/en/documents/scientific-guideline/guideline-pharmacokinetic-and-clinical-evaluation-modified-release-dosage-forms_en.pdf.

25. Dahan A, Yassen A, Romberg R, Sarton E, Teppema L, Olofsen E, et al. Buprenorphine induces ceiling in respiratory depression but not in analgesia. Br J Anaesth. 2006;96(5):627–32.

26. Yassen A, Olofsen E, Romberg R, Sarton E, Teppema L, Danhof M, et al. Mechanism-based PK/PD modeling of the respiratory depressant effect of buprenorphine and fentanyl in healthy volunteers. Clin Pharmacol Ther. 2007;81(1):50–8.

27. Hassman H, Strafford S, Shinde SN, Heath A, Boyett B, Dobbins RL. Open-label, rapid initiation pilot study for extended-release buprenorphine subcutaneous injection. Am J Drug Alcohol Abuse. 2023;49(1):43–52.

28. Santo T, Jr., Clark B, Hickman M, Grebely J, Campbell G, Sordo L, et al. Association of Opioid Agonist Treatment With All-Cause Mortality and Specific Causes of Death Among People With Opioid Dependence: A Systematic Review and Meta-analysis. JAMA Psychiatry. 2021;78(9):979–93.

29. TGA. Australian Public Assessment Report for Buprenorphine (Proprietary Product Name: Buvidal). 2019. p. 72.

30. Day RO. Ongoing challenges of off-label prescribing. Aust Prescr. 2023;46(4):86–9.

31. CATAG. Guiding Principles for the off-label use of medicines 2026 [Available from: https://catag.org.au/resource/off-label-guiding-principles/.

32. FDA. Sublocade prescribing information 2022 [Available from: https://www.accessdata.fda.gov/drugsatfda_docs/label/2022/209819s010lbl.pdf.

